# Night-shift nursing and childhood-adversity-related vulnerability show distinct associations with affective-somatic burden in young women

**DOI:** 10.64898/2026.12.14.26370498

**Authors:** Xueyan Wang, Hang Li, Jiangli Hu, Xuemei Liu, Yunqiong Wang, Michael Maes

## Abstract

**Background:** Night-shift nursing is associated with depressive symptoms and fatigue, but occupational exposure and psychological vulnerability are rarely examined together across affective and somatic symptom domains. This study compared symptom domains between nurses working rotating night shifts and non-shift-working women and explored associations of occupational status, childhood adversity, and psychological characteristics with overall symptom burden.

**Methods:** This cross-sectional study included 40 registered psychiatric nurses working rotating night shifts and 41 women without current night-shift exposure (30 final-year postgraduate nursing students in daytime clinical training and 11 community comparators). Participants were aged 19 to 35 years. Analysis of covariance compared state anxiety, depression, and somatic composite scores between groups, adjusting for age, education, and body mass index. Exploratory partial least squares structural equation modeling examined occupational status, childhood adversity, trait anxiety, rumination, and other candidate characteristics, including direct, indirect and interaction effects. The exploratory model was refined by removing nonsignificant structural paths.

**Results:** Adjusted group differences were significant for depression (F(1,76) = 5.009, p = 0.028, partial η² = 0.062) and the somatic composite (F(1,76) = 7.996, p = 0.006, partial η² = 0.095), but not current anxiety (p = 0.317). Depression and somatic scores were higher in night-shift nurses. Night-shift status was positively associated with the overall symptom factor (β = 0.152, p = 0.007), alongside trait anxiety (β = 0.755, p < 0.001) and rumination (β = 0.180, p = 0.018). Emotional childhood adversity was associated with trait anxiety (β = 0.585, p < 0.001), which was associated with rumination (β = 0.689, p < 0.001). Emotional adversity was indirectly associated with overall burden through trait anxiety (p < 0.001) and the trait anxiety-rumination sequence (p = 0.027). Tested occupational-psychological links and interactions were nonsignificant. The retained model accounted for 79.2% of symptom-factor variance in this sample.

**Conclusions:** Night-shift nursing status and childhood adversity-related psychological vulnerability showed distinct associations with affective-somatic symptom burden in the exploratory model. Their separate associations support coordinated attention to work schedules and recovery, alongside support addressing anxiety proneness and rumination.

## INTRODUCTION

Shift work is an essential feature of modern healthcare. Rotating schedules, including overnight duties, allow nursing services to meet continuous clinical needs but also place demands on nurses’ health and recovery. Because overnight care remains necessary, understanding and addressing the health burden of night-shift work is an important occupational health priority in nursing (1).

Night-shift work has been linked to poorer mental and physical health (2), with greater vulnerability among women (3,4). Longitudinal evidence indicates an increased risk of poor mental health, particularly depressive symptoms, among shift workers (5). Studies in nurses have also linked night work to sleep and circadian disruption, fatigue, and poorer self-perceived physical and emotional well-being (6–9), with longitudinal evidence in elevated levels of depression, anxiety, insomnia, and chronic fatigue (10,11). However, these associations vary across studies and symptom domains. For example, Øyane et al. (2013) found associations of night work with insomnia and chronic fatigue but not anxiety or depression. Individual differences in shift-work tolerance further suggest that work schedules alone may not fully account for the observed symptom burden (12). These findings highlight the importance of examining both emotional and physical symptoms while considering individual vulnerability alongside occupational exposure.

Personal history and psychological characteristics provide a complementary perspective on individual vulnerability. Adverse childhood experiences (ACEs) have been associated with depressive and anxiety symptoms in adulthood, with trait anxiety and rumination implicated in adversity-related psychological difficulties (13,14). In nurses, trait anxiety was also associated with fatigue alongside state-anxiety and depressive symptoms (15), while longitudinal research identifies rumination as a shared process linking depression and anxiety (16). Additionally, broad personality traits may also contribute to susceptibility to distress: prospective research in nursing students has linked neuroticism with subsequent psychological morbidity and burnout (17). These characteristics therefore capture different but potentially related aspects of vulnerability relevant to affective-somatic symptom burden.

What remains less clear is how occupational exposure and individual vulnerability relate to symptom burden when considered simultaneously. Does night-shift status remain associated with symptoms after accounting for childhood adversity and psychological characteristics? Do these characteristics help explain the occupational association or modify its strength? A further consideration concerns the outcomes examined. Depression, current anxiety, fatigue, and other somatic complaints represent distinguishable aspects of well-being, but their overlap may also reflect a broader affective–somatic burden. Examining separate symptom domains can identify specific group differences, whereas modeling their shared variance can characterize overall symptom burden. Combining these perspectives may provide a more integrated understanding of the occupational and psychological correlates of emotional and physical well-being.

The present study examined young female psychiatric nurses undertaking regular rotating night shifts and non-shift-working female comparators, predominantly postgraduate nursing students in daytime clinical training, using a three-step analytical approach. First, we constructed depression, current anxiety, and somatic composite scores from the measured symptom and physical well-being indicators, with fatigue included in the somatic domain. Second, we compared these domains between groups using analysis of covariance adjusted for age, education, and body mass index (BMI). Third, we used exploratory partial least squares structural equation modeling to examine night-shift status, childhood adversity, personality traits, trait anxiety, and rumination as candidate predictors of a shared affective–somatic symptom factor, including potential direct, indirect, and moderation relationships. We aimed to examine the independent and interrelated associations of occupational shift-work status and life-course psychological vulnerability with domain-specific symptoms and overall affective–somatic symptom burden.

## METHODS

### Study design and participants

This cross-sectional observational study compared women with and without current rotating night-shift nursing exposure. Eligible participants were women aged 18–35 years who were able to complete all assessments and provided written informed consent. Exclusion criteria were pregnancy or breastfeeding; major neurological disease, severe medical illness, autoimmune or inflammatory disease, severe cardiovascular or cerebrovascular disease, or major psychiatric disorder; recent infection, surgery, or severe allergic reaction; use of immunosuppressive, immunomodulatory, hormonal, or psychotropic medication; and frequent analgesic use or high-dose antioxidant or omega-3 supplementation during the preceding three months.

Data were collected from December 11, 2025, to May 8, 2026. Both groups were assessed during the same recruitment period at broadly comparable times of day to reduce systematic temporal differences between groups. The analysis included 81 women. The 40 registered psychiatric nurses worked at Sichuan Provincial Center for Mental Health, Sichuan Provincial People’s Hospital, China, and had worked regular rotating night shifts for at least three consecutive months before assessment. Of the 41 comparators, 30 were final-year master’s students in nursing undertaking daytime clinical training in other departments of Sichuan Provincial People’s Hospital. They performed routine ward-based nursing duties broadly similar to the daytime duties of employed nurses and had no rotating or night shifts. The other 11 comparators were women of similar age without night-shift work, recruited through the social networks of participating nurses and nursing students.

Assessments were completed in the morning following the shift sequence summarized in Table 1. For the night-shift group, the sequence comprised a day shift, a daytime work period followed by an overnight shift, an evening shift, and study assessment on the following morning. Testing did not take place immediately after completion of the overnight shift but rather on the morning following the subsequent evening shift. Comparators were instructed to maintain their usual daily routines and to avoid staying up late during the week preceding assessment.

**Table 1.** Work sequence and timing of assessment in rotating-night-shift nurses.

|  | Time | Activity |
|---|---|---|
| Day 1 | 08:30 | Start work |
| Day shift | 12:00 | End work |
|  | 14:00 | Start work |
|  | 17:30 | End work |
| Day 2 | 08:00 | Start work |
| Late night shift | 14:00 | End work |
|  | 22:00 | Start work |
| Day 3 | 09:00 | End work |
| Early night shift | 17:30 | Start work |
|  | 22:00 | End work |
| Day 4 | 08:30 | Start assessment |
| Test day | 12:00 | End assessment |

The ethics committee of the School of Medicine, University of Electronic Science and Technology of China, approved the study (approval no. 34181). All participants provided written informed consent.

### Measures

Age and years of education were recorded. Height, weight, and waist circumference were measured, and BMI was calculated as weight in kilograms divided by height in meters squared. Metabolic syndrome status was reported as assessed using the 2009 harmonized criteria (18). Cigarette and alcohol use were additionally assessed using the Fagerström Test for Nicotine Dependence (19,20) and the Alcohol Use Disorders Identification Test-Consumption (21,22) respectively.

Childhood adversity was assessed with the Childhood Trauma Questionnaire–Short Form (CTQ-SF) (23), which measured the emotional neglect and emotional abuse subscales, physical neglect and physical abuse subscales, and sexual abuse subscale. State and trait anxiety were assessed with the State–Trait Anxiety Inventory (STAI) (24). The state-anxiety score contributed to the current anxiety composite. The trait score was modeled separately as an explanatory variable. Rumination, brooding, and reflection were represented by the Ruminative Responses Scale (RRS) score used in the analysis (25). The Big Five personality dimensions were also considered as candidate explanatory variables.

Depressive symptoms were assessed with the Beck Depression Inventory-II (BDI-II) (26). The Profile of Mood States (POMS) provided depression, anxiety, fatigue, and activity scores (27). Somatic complaints were assessed with the Somatic Symptom Scale-8 (SSS-8) (28), and physical quality of life was assessed with the physical health domain of the brief World Health Organization Quality of Life questionnaire (WHOQOL-BREF) (29).

Domain composites were calculated as arithmetic means of standardized component scores. The depression composite combined the BDI-II score, POMS depression, and reverse-scored POMS activity. The current anxiety composite combined STAI state anxiety and POMS anxiety. The somatic composite combined the SSS-8 score, POMS fatigue, and reverse-scored WHOQOL-BREF physical health. Higher scores indicated greater symptom burden in all three domains.

### Statistical analysis

Descriptive analysis and group comparisons were performed using IBM SPSS Statistics 30.0. Continuous demographic and anthropometric characteristics were summarized as means and standard deviations (SDs) and compared using unadjusted one-way analysis of variance (ANOVA). Categorical variables were examined using contingency-table analysis with chi-square tests. For the three domain composites, analysis of covariance (ANCOVA) included group as a fixed factor and age, years of education, and BMI as covariates. We report unadjusted group means and SDs, F statistics and partial eta-squared (partial η²) for the adjusted group terms. We applied the Benjamini–Hochberg false discovery rate (FDR) correction across the three domain comparisons.

Partial least squares structural equation modeling (PLS-SEM) was performed in SmartPLS 4.1.1.4. The initial model considered night-shift status, age, education, BMI, childhood adversity, the Big Five domains, trait anxiety, and rumination. We tested direct and indirect associations and whether psychological characteristics modified the occupational association. We refined the model using bootstrap support and conceptual relevance. The retained model included binary night-shift status and single indicators for standardized trait anxiety and rumination. Emotional adversity (emotional abuse and neglect) and overall symptom burden (the three domain composites) were modeled reflectively using Mode A. The retained model did not include demographic covariates.

We evaluated outer loadings, Cronbach’s α, reliability coefficients ρ_A_ and ρ_C,_ and average variance extracted (AVE, threshold 0.50). We examined software-reported heterotrait–monotrait ratios (HTMT) against a 0.90 heuristic and reported standardized path coefficients, R^2^ and the standardized root mean square residual (SRMR). Direct, indirect, and total associations were evaluated with 5,000 bootstrap resamples and bias-corrected 95% confidence intervals, and two-tailed tests (p < 0.05). Internal predictive performance was assessed by PLSpredict and the cross-validated predictive ability test (CVPAT), using 10 folds and 10 repetitions. We examined indicator-level Q^2^ _predict_, root mean square error (RMSE) and mean absolute error (MAE) against indicator-average (IA) and linear-model (LM) benchmarks. CVPAT compared average prediction loss with IA. An elevated HTMT for trait anxiety and the symptom factor prompted a post hoc model omitting trait anxiety and allowing emotional adversity to relate directly to rumination and symptoms.

To improve comparability in daytime ward duties, we repeated both the ANCOVAs and the PLS-SEM analysis with the comparison group restricted to nursing students.

## RESULTS

### Participant characteristics and group comparisons

Table 2 presents the demographic and anthropometric characteristics. Nurses were older than the comparators (mean ages 28.725 and 24.342 years, respectively; F(1,79) = 44.987, p < 0.001, partial η² = 0.363). No statistically significant group differences were detected for education, BMI, or waist circumference. None of the participants met the criteria for metabolic syndrome, and none reported smoking or alcohol dependence.

**Table 2.** Participant characteristics and unadjusted group comparisons.

|  | Shift-work group<br>(N = 40) |  | Control group<br>(N = 41) |  | ANOVA |  |  |
|  | **Mean** | *SD* | **Mean** | *SD* | F (1, 79) | p | partial η² |
|---|---|---|---|---|---|---|---|
| ***Demographic characteristics*** |  |  |  |  |  |  |  |
| Age (Years) | **28.725** | *3.178* | **24.342** | *2.689* | 44.987 | <0.001 | 0.363 |
| Education (Years) | **17.100** | *1.661* | **16.805** | *2.003* | 0.520 | 0.473 | 0.007 |
| ***Anthropometric parameters*** |  |  |  |  |  |  |  |
| BMI (kg/m<sup>2</sup>) | **20.511** | *2.478* | **21.123** | *2.573* | 1.188 | 0.279 | 0.015 |
| Waist circumference (cm) | **69.375** | *8.527* | **71.024** | *7.101* | 0.897 | 0.347 | 0.011 |

In the ANCOVAs adjusted for age, education, and BMI, group differences were significant for depression (F(1,76) = 5.009, p = 0.028, partial η² = 0.062) and somatic symptoms (F(1,76) = 7.996, p = 0.006, partial η² = 0.095). The current anxiety composite did not show a statistically significant group difference (F(1,76) = 1.014, p = 0.317, partial η² = 0.013). The corresponding FDR-adjusted p values were 0.042, 0.018, and 0.317, respectively, as shown in Table 3. Unadjusted depression and somatic scores were higher in nurses. With nursing students as the sole comparison group, only the somatic composite showed a significant group difference (FDR-corrected p = 0.036).

**Table 3.**
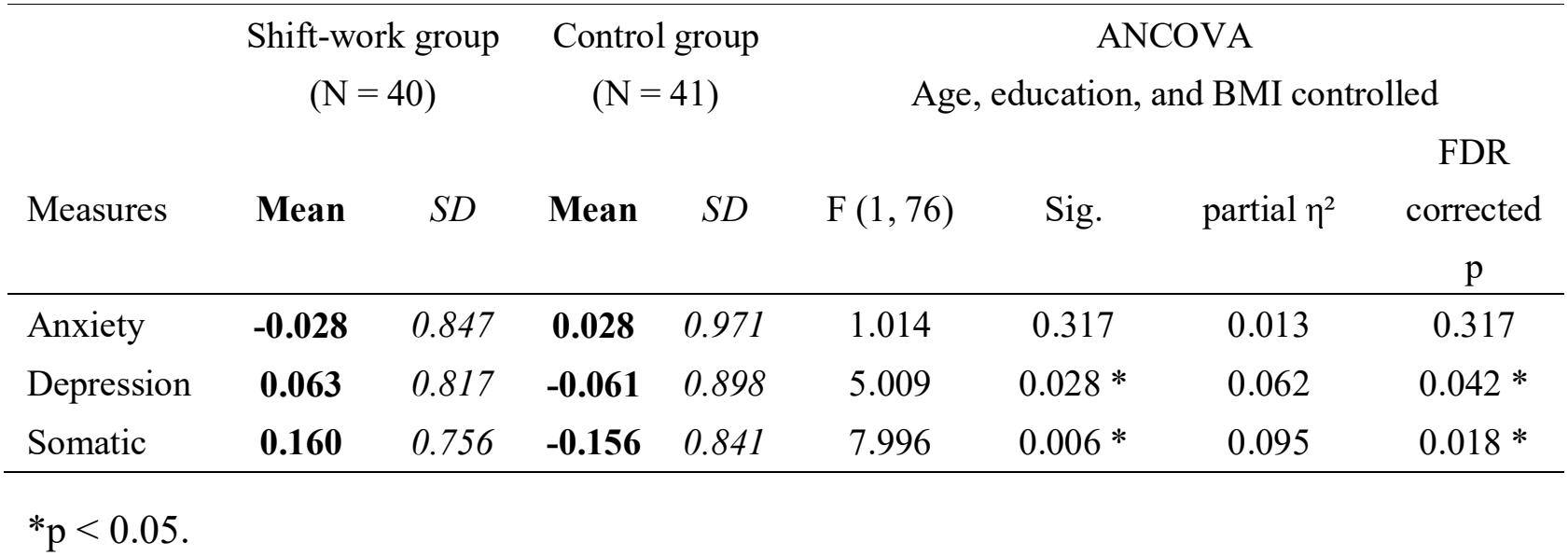
Domain composite scores and adjusted group comparisons.

### Structural model

In the initial PLS-SEM model, none of the tested direct associations involving age were statistically significant. We also found no evidence of mediation or moderation involving age. Age was therefore omitted from the final model. As shown in Table 4, reflective indicator loadings ranged from 0.771 to 0.930 (all p < 0.001). Composite reliability and AVE were 0.838 and 0.722 for emotional childhood adversity and 0.943 and 0.846 for the symptom factor, respectively. Cronbach’s α was 0.634 for emotional adversity and 0.909 for symptoms. Saturated- and estimated-model SRMR values were 0.075 and 0.080, respectively.

**Table 4.** Reliability and convergent validity of the reflective measurement model.

| **Construct** | **Indicator** | **Loadings** | **p** | **α** | **ρ<sub>A</sub>** | **ρ<sub>C</sub>** | **AVE** |
|---|---|---|---|---|---|---|---|
| Emotional adversity | Emotional neglect | 0.922 | <0.001 | 0.634 | 0.742 | 0.838 | 0.722 |
|  | Emotional abuse | 0.771 | <0.001 |  |  |  |  |
| Symptom factor | Current anxiety | 0.900 | <0.001 | 0.909 | 0.909 | 0.943 | 0.846 |
|  | Depression | 0.930 | <0.001 |  |  |  |  |
|  | Somatic symptom | 0.929 | <0.001 |  |  |  |  |

Α, Cronbach’s alpha. ρ<sub>A</sub> and ρ<sub>C</sub>, reliability coefficients. AVE, average variance extracted.

**Table 5.** Structural associations in the structural model (see next page). Total, total indirect and specific indirect effects of the structural model.

| **Associations** | **Standardized β** | **Bootstrap t** | **95% CI** | **p** |
|---|---|---|---|---|
| **A Direct association** |  |  |  |  |
| Night shift → Symptoms | 0.152 | 2.707 | [0.042, 0.262] | 0.007 |
| Emotional adversity → Trait anxiety | 0.585 | 7.779 | [0.398, 0.705] | <0.001 |
| Trait anxiety → Rumination | 0.689 | 11.882 | [0.542, 0.778] | <0.001 |
| Trait anxiety → Symptoms | 0.755 | 11.549 | [0.622, 0.878] | <0.001 |
| Rumination → Symptoms | 0.180 | 2.368 | [0.034, 0.329] | 0.018 |
| **B Specific indirect associations** |  |  |  |  |
| Emotional adversity → Trait anxiety → Symptoms | 0.442 | 5.756 | [0.287, 0.588] | <0.001 |
| Emotional adversity → Trait anxiety → Rumination | 0.403 | 5.495 | [0.236, 0.527] | <0.001 |
| Emotional adversity → Trait anxiety → Rumination → Symptoms | 0.073 | 2.215 | [0.015, 0.142] | 0.027 |
| Trait anxiety → Rumination → Symptoms | 0.124 | 2.314 | [0.024, 0.233] | 0.021 |
| **C Total indirect association** |  |  |  |  |
| Emotional adversity → Symptom factor | 0.514 | 6.734 | [0.330, 0.638] | <0.001 |
| Emotional adversity → Rumination | 0.403 | 5.495 | [0.236, 0.527] | <0.001 |
| Trait anxiety → Symptom factor | 0.124 | 2.314 | [0.024, 0.233] | 0.021 |
| **D Total associations** |  |  |  |  |
| Emotional adversity → Trait anxiety | 0.585 | 7.779 | [0.398, 0.705] | <0.001 |
| Emotional adversity → Symptom factor | 0.514 | 6.734 | [0.330, 0.638] | <0.001 |
| Emotional adversity → Rumination | 0.403 | 5.495 | [0.236, 0.527] | <0.001 |
| Trait anxiety → Symptom factor | 0.879 | 28.499 | [0.797, 0.925] | <0.001 |
| Trait anxiety → Rumination | 0.689 | 11.882 | [0.542, 0.778] | <0.001 |
| Night shift → Symptom factor | 0.152 | 2.707 | [0.042, 0.262] | 0.007 |
| Rumination → Symptom factor | 0.180 | 2.368 | [0.034, 0.329] | 0.018 |

As Figure 1 shows, night-shift status (β = 0.152, p = 0.007), trait anxiety (β = 0.755, p < 0.001), and rumination (β = 0.180, p = 0.018) were positively associated with the symptom factor, accounting for 79.2% of its variance. Emotional adversity was associated with trait anxiety (β = 0.585, p < 0.001; R² = 0.342), which was associated with rumination (β = 0.689, p < 0.001; R² = 0.474). The tested links between night-shift status and psychological characteristics and the tested interaction terms did not reach statistical significance.

**Figure 1.**
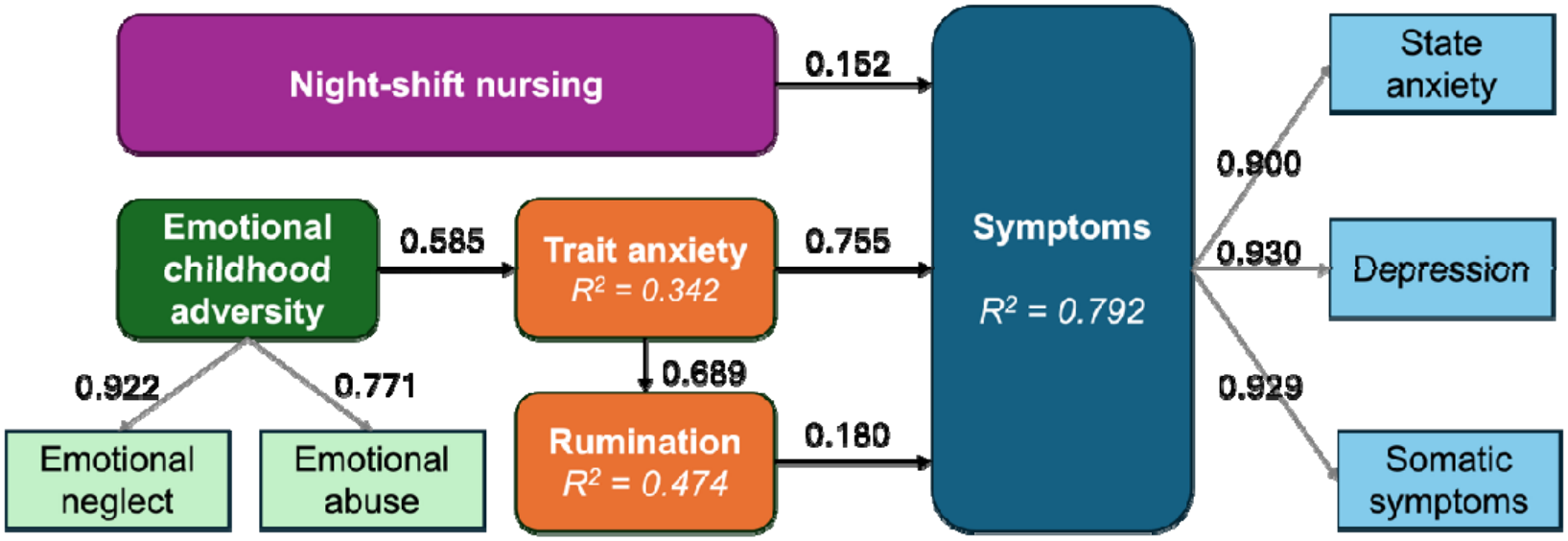
Retained structural model of affective–somatic symptom burden. Values beside structural paths are standardized coefficients (β). Values on arrows to the two adversity indicators and the three symptom indicators are outer loadings. R^2^ is the proportion of variance explained for each endogenous construct. All displayed structural paths had p < 0.05.

Emotional adversity was indirectly associated with symptoms through trait anxiety (β = 0.442, p < 0.001) and sequentially through trait anxiety and rumination (β = 0.073, p = 0.027), with a total indirect association of β = 0.514 (p < 0.001). Trait anxiety was also indirectly associated with symptoms through rumination (β = 0.124, p = 0.021; Table 5).

In the analysis restricted to nurses and nursing students, all direct, indirect, and total effects showed the same direction and significance pattern as in the full sample when the comparison group was restricted to nursing students.

### Predictive performance

As Table 6 shows, all endogenous indicators had positive Q^2^ predict values (0.158 – 0.349). PLS-SEM RMSE was slightly lower than the linear-model benchmark for every indicator; MAE was lower for four indicators and equal at the reported precision for current anxiety. CVPAT indicated lower prediction loss than the IA benchmark for the model overall (loss difference = −0.210, p = 0.015), symptoms (−0.192, p = 0.019), and trait anxiety (−0.313, p = 0.017). The rumination comparison was not significant (p = 0.054).

**Table 6.**
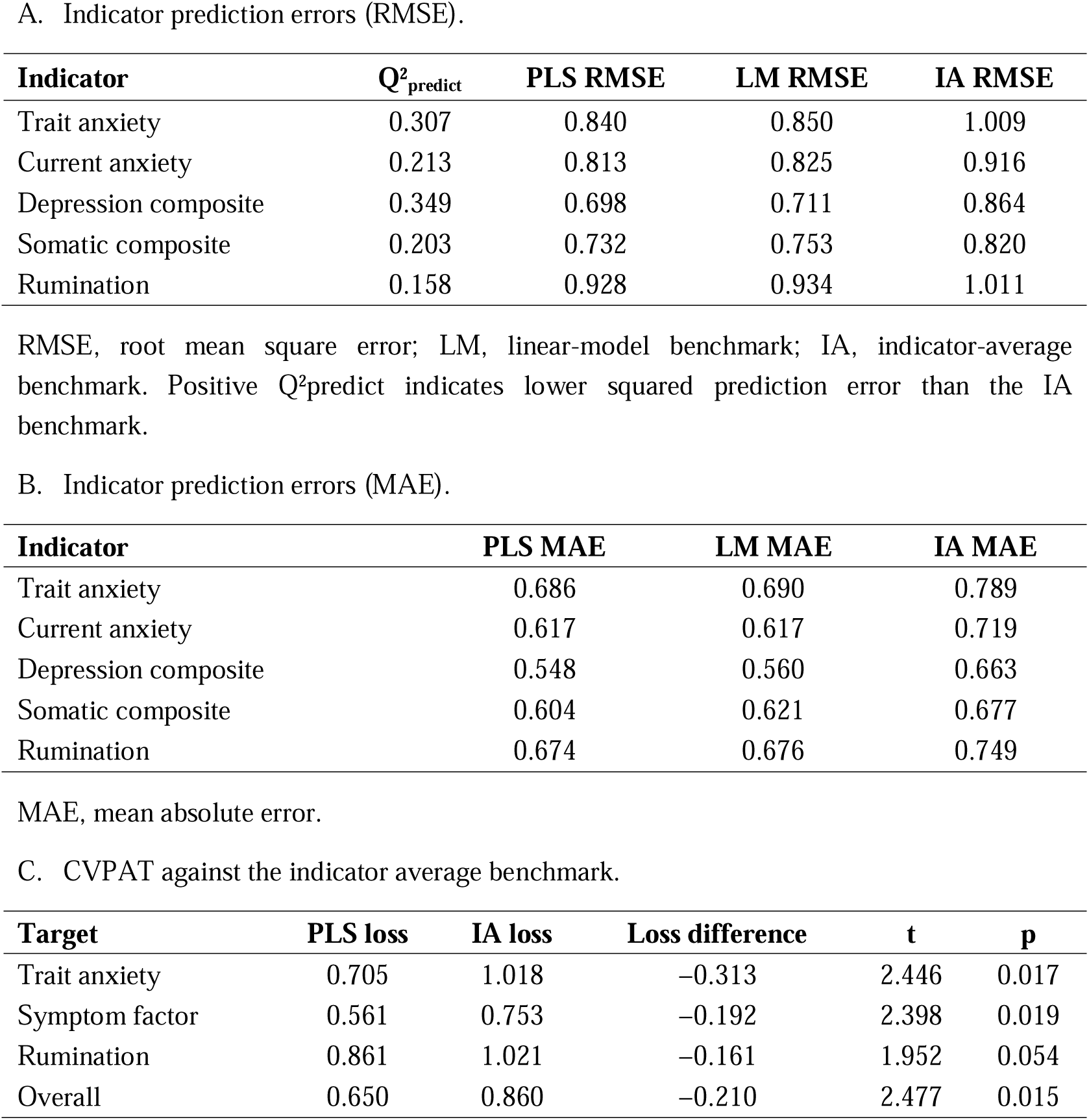
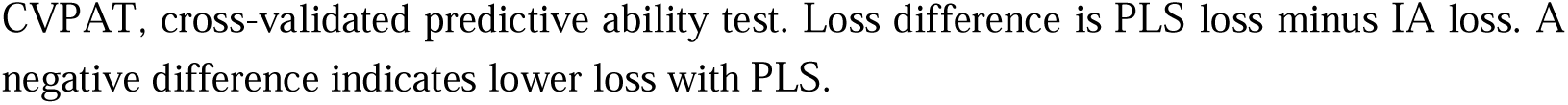
Predictive performance in repeated cross-validation.

| A. Indicator prediction errors (RMSE). |  |  |  |  |  |
| **Indicator** | **Q<sup>2</sup><sub>predict</sub>** | **PLS RMSE** | **LM RMSE** | **IA RMSE** |  |
|---|---|---|---|---|---|
| Trait anxiety | 0.307 | 0.840 | 0.850 | 1.009 |  |
| Current anxiety | 0.213 | 0.813 | 0.825 | 0.916 |  |
| Depression composite | 0.349 | 0.698 | 0.711 | 0.864 |  |
| Somatic composite | 0.203 | 0.732 | 0.753 | 0.820 |  |
| Rumination | 0.158 | 0.928 | 0.934 | 1.011 |  |
| B. Indicator prediction errors (MAE). |  |  |  |  |  |
| **Indicator** | **PLS MAE** | **LM MAE** | **IA MAE** |  |  |
| Trait anxiety | 0.686 | 0.690 | 0.789 |  |  |
| Current anxiety | 0.617 | 0.617 | 0.719 |  |  |
| Depression composite | 0.548 | 0.560 | 0.663 |  |  |
| Somatic composite | 0.604 | 0.621 | 0.677 |  |  |
| Rumination | 0.674 | 0.676 | 0.749 |  |  |
| C. CVPAT against the indicator average benchmark. |  |  |  |  |  |
| **Target** | **PLS loss** | **IA loss** | **Loss difference** | **t** | **p** |
| Trait anxiety | 0.705 | 1.018 | −0.313 | 2.446 | 0.017 |
| Symptom factor | 0.561 | 0.753 | −0.192 | 2.398 | 0.019 |
| Rumination | 0.861 | 1.021 | −0.161 | 1.952 | 0.054 |
| Overall | 0.650 | 0.860 | −0.210 | 2.477 | 0.015 |

RMSE, root mean square error; LM, linear-model benchmark; IA, indicator-average benchmark. Positive Q<sup>2</sup>predict indicates lower squared prediction error than the IA benchmark.
MAE, mean absolute error.
CVPAT, cross-validated predictive ability test. Loss difference is PLS loss minus IA loss. A negative difference indicates lower loss with PLS.

### Discriminant validity and sensitivity analysis

The software-reported HTMT between trait anxiety and the symptom factor was 0.912, above the 0.90 heuristic (Supplementary Table 1). In the model without trait anxiety, night-shift status remained associated with symptoms (β = 0.195, p = 0.013). Emotional adversity was associated with symptoms both directly (β = 0.354) and indirectly through rumination (β = 0.241, both p < 0.001) (Supplementary Table 2).

## DISCUSSION

This study identified two relatively independent, coexisting pathways associated with affective–somatic symptom burden: a direct association with night-shift status and an emotional childhood adversity-related pathway involving trait anxiety and rumination. Complementary domain comparisons revealed adjusted group differences in depression and the somatic composite, which included fatigue, but not in current anxiety. Examining these pathways within a common model clarifies how occupational exposure and individual psychological vulnerability jointly relate to current well-being. Their distinct associations support a coordinated approach to nurses’ health that combines organizational measures addressing working conditions and recovery with individual psychological support targeting anxiety proneness and rumination.

### Night-shift exposure and affective-somatic health

The occupational finding was supported at two complementary analytical levels. The covariate-adjusted comparisons detected differences in depression and somatic symptoms. The structural model linked night-shift status to a broader affective–somatic burden shared across depressive symptoms, current anxiety, and somatic symptoms. Depressive symptoms and fatigue-related physical complaints were therefore prominent features of this broader occupational pattern. Moreover, the somatic group difference persisted when the comparison group was restricted to nursing students with similar daytime ward duties. This gives particular weight to fatigue and physical complaints when assessing nurses’ well-being across rotating shifts. These findings accord with longitudinal evidence linking shift work to depressive symptoms (5) and fatigue (30,31).

Sleep and circadian disruption offer a plausible connection between night work and these symptoms(10). A rotating schedule requires wakefulness during the biological night while restricting sleep and recovery opportunities during the day. In experimental crossover studies, circadian misalignment worsened mood and well-being during simulated shift work (32). Prospective evidence also links the emergence of shift-work disorder with increases in depressive and anxiety symptoms after workers begin rotating schedules (33). These experimental and longitudinal findings support a process in which altered timing and disturbed sleep compromise affective well-being and recovery.

Fatigue adds a physical dimension to this occupational burden. In Norwegian nurses, current night work was associated with chronic fatigue and insomnia even when associations with anxiety and depression were not detected (11). Research in intensive care staff also links cumulative night duties with sleep disturbance, fatigue and mental health outcomes (2). Our somatic composite combined fatigue with physical complaints and lower physical quality of life, capturing the wider experience of diminished physical well-being. Moreover, testing followed an intervening evening shift, so the pattern concerns symptoms in the context of a rotating work sequence rather than only the immediate end of an overnight duty. This makes the adequacy of recovery across successive shifts a relevant occupational consideration.

The absence of a significant group difference in current anxiety suggests that the occupational contrast was not uniform across symptom domains. Similar heterogeneity appears in prior nursing research: Øyane et al. (2013) identified night-work associations with insomnia and fatigue but not anxiety or depression. Current anxiety is sensitive to immediate demands in several areas of life, and non-shift status does not imply an absence of anxiety-provoking circumstances.

The composition of the comparison group provides a relevant explanation. Most comparators were graduate nurse interns, whose training and transition into clinical employment may involve performance evaluation, unfamiliar responsibilities, and uncertainty about future work. In nursing students followed through clinical placements, lack of skills, uncertainty and powerlessness were prominent stressors, and state anxiety changed across the placement period (34). These demands could narrow the current-anxiety contrast with employed nurses even when the sources of distress differ. Graduation, employment, and financial concerns are additional possibilities for this life stage, rather than measured explanations in the present study.

This group-level finding is compatible with the strong individual-level association of trait anxiety with overall symptoms. The group comparison addressed whether current anxiety differed between occupational groups. The structural path addressed whether people with greater anxiety proneness reported greater affective–somatic burden across the sample. Similar average current-anxiety levels can therefore coexist with substantial variation in trait anxiety and its association with depression, physical complaints, and fatigue.

### Emotional childhood adversity and psychological vulnerability

Emotional childhood adversity was linked to overall symptom burden through trait anxiety, with an additional sequential route involving rumination. This pattern situates current symptoms within a life-course context: difficulties associated with emotional abuse or neglect may remain relevant when adults encounter occupational demands. Deguchi et al. (2021) identified a comparable maltreatment–trait anxiety–rumination–depression sequence in nonclinical adults, while Kim et al. (2017) related childhood trauma and rumination to depression and state anxiety. The present model extends this line of evidence to a broader affective–somatic outcome considered alongside nursing-related occupational status.

The retained adversity construct specifically concerned emotional abuse and emotional neglect. These experiences can be relevant to expectations of threat, access to emotional reassurance and the appraisal of later stressful events. The association with trait anxiety is consistent with such a vulnerability pattern, and the subsequent rumination branch identifies repetitive negative thinking as another process linking emotional history to present distress. Their joint contribution helps explain why current well-being may remain associated with personal history even after the occupational group contrast is represented.

Trait anxiety had the strongest direct association with the overall symptom factor. As a tendency to anticipate threat and experience anxiety across situations, it can increase the emotional demands of everyday events and sustain physiological arousal. Its relevance therefore extends beyond the presence of a current anxiety group difference. Nursing-specific evidence links trait anxiety with fatigue through depressive and state-anxiety symptoms (15), supporting the interpretation that anxiety proneness spans affective and physical aspects of distress.

The current anxiety composite included state anxiety and POMS tension–anxiety, while trait anxiety entered the model separately. The elevated HTMT (0.912) indicates substantial overlap between trait anxiety and reported symptoms and qualifies the magnitude of their association. When trait anxiety was omitted, the association of night-shift status with symptoms and the indirect association of emotional adversity through rumination were still evident.

Rumination contributed to overall symptoms alongside trait anxiety and formed part of the sequential adversity-related pathway. This distinguishes a repetitive cognitive process from a general tendency toward anxiety. Attention repeatedly directed toward distress, its causes and its consequences can prolong negative mood and make it harder to disengage from unresolved concerns. Longitudinal research identifies rumination as a shared process in the prospective relationship between depression and anxiety (16).

The physical relevance of repetitive thinking is supported by occupational research linking affective work-related rumination with poorer sleep and greater acute and chronic fatigue (35). Although work-focused rumination differs from the depressive rumination measured here, the findings provide a related explanation: continued mental engagement with distress can compete with opportunities for rest and recovery. In our model, the rumination path captures a further contribution to symptom burden beyond trait anxiety, making it a relevant target for individual psychological support.

### Occupational and psychological associations and their nursing implications

Night-shift status remained associated with symptoms alongside adversity-related psychological characteristics. The tested interactions did not reach significance. Together, these findings underscore the importance of considering both working circumstances and personal vulnerability when discussing depressive symptoms, fatigue, and physical well-being.

This distinction supports action at both organizational and individual levels. The occupational branch directs attention to shift design, cumulative workload, and sufficient recovery between duties. A cluster randomized trial in hospital units found that reducing short intervals between shifts improved insomnia and daytime sleepiness (36), providing direct intervention evidence for protecting recovery time. In the present context, monitoring depressive symptoms and fatigue-related complaints together would also capture burden that an anxiety-only assessment could miss.

The psychological branch directs attention to accessible support for anxiety proneness and repetitive negative thinking, with sensitivity to individuals’ histories and preferences. Rumination is a potentially modifiable process: a randomized trial in adults with residual depression found improved symptoms when rumination-focused cognitive-behavioral therapy was added to usual care (37). This supports developing and evaluating approaches that address persistent negative thinking in occupational-health services.

These forms of support address different needs. Nurse managers can review recovery time across a full rotation, while occupational-health teams can offer confidential support to nurses who report persistent worry or rumination. Prospective evaluation could test whether combining these approaches improves affective-somatic symptoms and overall well-being.

### Limitations

The cross-sectional design establishes associations at one assessment. The 81 young women were recruited at a single center and through participant networks. Differences in age, professional role and experience mean that night-shift status also captures aspects of employment and career stage. Retrospective adversity reports and concurrent self-report measures may share reporting biases. The modest sample size limits precision, particularly for interactions.

## Conclusion

Rotating-night-shift status and emotional childhood adversity-related vulnerability showed distinct, coexisting associations with affective–somatic symptoms. Domain comparisons identified differences in depression and a somatic composite that included fatigue; the joint model linked night-shift status directly with overall burden and emotional adversity indirectly through trait anxiety and rumination. These findings support simultaneous attention to organizational conditions for work and recovery and individual psychological support.

## Data Availability

All data produced in the present study are available upon reasonable request to the authors.

---

**Supplementary Table 1.** HTMT values.

| **Construct pair** | **Primary** | **Without trait anxiety predictor** |
|---|---|---|
| Trait anxiety / Emotional adversity | 0.701 | Not modeled |
| Night shift / Emotional adversity | 0.156 | 0.156 |
| Night shift / Trait anxiety | 0.056 | Not modeled |
| Symptom factor / Emotional adversity | 0.73 | 0.73 |
| Symptom factor / Trait anxiety | 0.912 | Not modeled |
| Symptom factor / Night shift | 0.114 | 0.114 |
| Rumination / Emotional adversity | 0.504 | 0.504 |
| Rumination / Trait anxiety | 0.689 | Not modeled |
| Rumination / Night shift | 0.135 | 0.135 |
| Rumination / Symptom factor | 0.711 | 0.711 |

HTMT, heterotrait–monotrait ratio.

**Supplementary Table 2.** Model without the trait anxiety.

| **Association** | **β** | **Bootstrap t** | **p** |
|---|---|---|---|
| **Direct associations** |  |  |  |
| Emotional adversity → Symptom factor | 0.354 | 3.498 | <0.001 |
| Emotional adversity → Rumination | 0.434 | 4.854 | <0.001 |
| Night shift → Symptom factor | 0.195 | 2.477 | 0.013 |
| Rumination → Symptom factor | 0.556 | 7.435 | <0.001 |
| **Specific indirect association** |  |  |  |
| Emotional adversity → Rumination → Symptom factor | 0.241 | 3.859 | <0.001 |
| **Total associations** |  |  |  |
| Emotional adversity → Symptom factor | 0.595 | 6.467 | <0.001 |
| Emotional adversity → Rumination | 0.434 | 4.854 | <0.001 |
| Night shift → Symptom factor | 0.195 | 2.477 | 0.013 |
| Rumination → Symptom factor | 0.556 | 7.435 | <0.001 |

β is the standardized path coefficient. In this post hoc model, emotional childhood adversity was linked directly to both rumination and the symptom factor. The model also included paths from rumination and night-shift status to the symptom factor. Bootstrap tests used 5,000 resamples.

